# WinEvidence: A Training-free, Entity-aware Framework for Localizing Supporting Literature Evidence Sentences in the CIViC Database

**DOI:** 10.64898/2026.11.30.26369279

**Authors:** Ming Dai, Xiaolin Sun, Mengxi Chen, Peiqian Zhuang, Junren Jiang, Yiyang Song, Yi Shen, Lidan Luo, Yangri He, Dao-Ling Huang

**Author notes:** Equal contribution (Ming Dai, Xiaolin Sun).

## Abstract

**Background and objective:** The Clinical Interpretation of Variants in Cancer (CIViC) knowledge base connects curated evidence items to source publications, but it lacks sentence-level anchors for the supporting texts. We developed WinEvidence, a training-free, entity-aware framework that localizes and ranks supporting one- to three-sentence windows in PubTator-accessible literature.

**Methods:** For each CIViC evidence item, WinEvidence enumerates all contiguous one-, two- and three-sentence windows from its source PMID. Gene, disease, variant and therapy mentions are normalized using curated aliases and biomedical identifiers. Stage 1 ranks all windows using gene, disease, evidence type cues and therapy, when available. Stage 2 reranks only the top 20 Stage 1 windows through deterministic variant adjustments gated by target and match confidence. We evaluated WinEvidence on a challenge-enriched, internally annotated cohort of 199 CIViC evidence items, 195 of which could be mapped to PubTator sentence spans. Performance was compared with BM25 sentence-level retrieval, BM25 window retrieval, zero-shot MedCPT, and BGE with Hit@1, Hit@5, and mean reciprocal rank (MRR) estimated using PMID-cluster bootstrap confidence intervals.

**Results:** WinEvidence achieved a Hit@1 of 0.487 (95% CI, 0.401–0.570), a Hit@5 of 0.790 (0.726– 0.848), and an MRR of 0.596 (0.524–0.663), outperforming BM25 sentence-level retrieval (Hit@1, 0.267), BM25 window retrieval (0.195), zero-shot MedCPT (0.215) and BGE (0.200). Stage 2 reranking increased Top-1 successes from 87 to 95, recovering 8 Stage 1 errors without displacing any existing Top-1 hits. Among 9,031 CIViC evidence items, 8,996 (99.61%) were linked to at least one candidate window. Three repeated CPU-only executions required a mean processing time of 253.2 s and a mean peak memory usage of 6.44 GiB.

**Conclusions:** WinEvidence converts publication-level provenance into ranked, inspectable passage-level evidence for CIViC records. Its transparent scoring, high corpus coverage, and CPU-only execution support its use as an aid for evidence review, while retaining expert assessment and clinical judgment as the final decision steps.

## 1. Introduction

Precision oncology is increasingly strained by the widening gap between the volume of molecular evidence available to guide clinical decisions and the human capacity to interpret it [1–4]. As next-generation sequencing becomes routine, the supporting literature has been growing so rapidly and diversely that it overwhelms expert curation [5–7]. To transform this dispersed evidence into computable, reusable knowledge, several precision-oncology knowledge bases have been established [7–9]. Among these, CIViC is distinguished by its open, community-driven, and expert-moderated curation approach, which organizes predisposing, prognostic, diagnostic and therapeutic interpretations of gene–variant–disease–therapy relationships into structured Evidence Items [10–12]. However, CIViC currently links each Evidence Item only to its source publication, providing publication-level provenance without identifying the specific sentences that substantiate the curated statement [10]. This lack of sentence-level anchors creates a dual bottleneck. For expert review, curators must manually traverse full texts to locate supporting passages; for automated verification, downstream systems lack the minimal, inspectable evidence units required to ground their judgments. Consequently, publication-level provenance is insufficient for clinical-grade review, making it imperative to refine provenance from the publication level to the sentence level, thereby connecting the knowledge base, human curation, and computational verification.

This challenge can be formalized as evidence localization, which aims to identify and rank the minimal contiguous text unit within the source publication that directly supports a given CIViC Evidence Item. Because an evidence statement is not necessarily a verbatim quotation, this task requires experts to locate supporting passages manually, which is both time-consuming and error-prone [13]. Achieving sentence-level traceability not only facilitates curation review and quality assurance, but also serves as a critical input for subsequent computational verification. However, effective localization faces two primary challenges [14]. First, there is a significant lexical gap between structured records and source literature. This divergence is amplified by heterogeneous biomedical nomenclature, where genes, diseases, and variants are frequently expressed through diverse aliases, abbreviations, or alternative HGVS nomenclature [15–19]. Consequently, surface-level lexical matching becomes ineffective. Second, a single publication may support multiple distinct findings, with relevant context often distributed across adjacent sentences or non-abstract sections [20]. Therefore, the method must prioritize the specific text window corresponding to the queried record and its Evidence Type, rather than merely retrieving topically relevant text.

Recent advances in AI-assisted biomedical retrieval have significantly strengthened various stages of the evidence workflow [21–26]. In terms of resources, entity-centric platforms such as PubTator 3.0 have established large-scale annotation benchmarks and semantic search capabilities across PubMed and PMC full texts [27]. Complementing these resources, structured query expansion techniques have long been employed to mitigate vocabulary mismatches by incorporating ontologies, controlled vocabularies, and metadata fields into the ranking process [28, 29]. While these foundational tools excel at document-level retrieval and general publication discovery, they do not organize ranking around the specific structured fields of a knowledgebase record. Similarly, dense retrieval systems and language model pipelines have advanced publication discovery, oncology literature screening, and knowledgebase maintenance, but they typically prioritize general text similarity over the structured fields of a specific record [30–33].

Within the CIViC ecosystem, recent tools have begun to address this gap but primarily focus on adjacent pipeline stages. For instance, CIViC-Fact represents a significant advance by linking structured variant claims to expert-annotated evidence for claim verification [35], while CIViCmine extracts candidate sentences to prioritize curation efforts [20]. However, CIViC-Fact targets automated verification by retrieving 1000-character passages via neural models such as BGE to support downstream classification, rather than delivering a sentence-precise, minimal evidence unit for human inspection [35]. Consequently, the critical function of producing an inspectable, sentence-level ranking remains unfulfilled.

To bridge this gap, we propose WinEvidence, a training-free, entity-aware framework that links CIViC Evidence Items to ranked, contiguous one- to three-sentence supporting windows in their source publications. The training-free design is specifically tailored to the operational demands of clinical curation, ensuring reproducibility, interpretability, and robustness amidst the continuous evolution of biomedical literature and foundation models. By operating deterministically on standard CPUs without reliance on specific model versions, WinEvidence provides a durable solution for long-term curation workflows. Methodologically, WinEvidence directly models structured records and variant-match specificity. It enumerates all contiguous one-, two-, and three-sentence windows from the source PMID, normalizes mentions of genes, diseases, variants, and therapies, and applies a two-stage deterministic ranking. Because all scores derive from deterministic adjustments rather than learned parameters, the decision-making process remains fully transparent, traceable, and inspectable.

Our contributions are threefold. First, we provide a training-free, entity-aware framework for sentence-window localization that refines publication-level provenance into inspectable sentence-level evidence. Second, we evaluate the framework on a challenge-enriched, internally annotated cohort against lexical and zero-shot dense baselines. Under the short-window localization protocol, WinEvidence demonstrates superior effectiveness (Hit@1 = 0.487, Hit@5 = 0.790, MRR = 0.596) compared to BM25 [36] (sentence-level 0.267, window 0.195), zero-shot MedCPT [37] (0.215), and BGE [38] (0.200). Third, characterized by high corpus coverage (8,996 of 9,031 items, 99.61%), efficient CPU-only execution (mean 253.2 s, mean peak memory 6.44 GiB), and an integrated review interface, WinEvidence offers a deployable aid for knowledge-base curators, biomedical researchers, and clinical professionals, while retaining expert judgment as the final decision step.

## 2. Materials and methods

### 2.1 Data sources and annotation for evaluation

This study was based on public CIViC records and corresponding literature retrieved via PubTator Central. A frozen snapshot of the CIViC database, obtained through the official API on 6 September 2025, yielded 9,031 analyzable Evidence Items (EIDs). For each item, we extracted structured fields including source PMID, gene, variant, disease, evidence type, and therapy (where applicable), while CIViC Statements were retained solely as contextual reference. Publications in BioC XML format were categorized by PMID as full-text-enabled or abstract-only (Table S1). The 9,031 EIDs mapped to 3,179 unique PMIDs (732 full-text-enabled, 2,447 abstract-only), covering 4,117 and 4,879 EIDs respectively, with 35 EIDs lacking retrievable texts.

As WinEvidence is a training-free framework, no annotated data were used for model optimization; human annotations were collected exclusively to establish a gold-standard reference for evaluating retrieval performance. To capture diverse retrieval conditions, 400 EIDs were sampled based on an earlier rule-based retrieval pipeline employing hard entity-matching constraints, comprising 200 retrieved and 200 unretrieved records. Sampling was further stratified by Evidence Type and fusion status and, for retrieved records only, by window scope and scope-specific score quartiles derived from the same pipeline. The final WinEvidence replaced this hard-matching filter with exhaustive window enumeration and entity-aware ranking; historical retrieval status therefore defined the sampling strata but did not constrain the retrieval outcomes of the final framework. Due to the conclusion of the planned annotation period, 199 records were fully annotated and retained, and completion bias was assessed by comparing completed and uncompleted records across all strata. Of these, 195 mapped to PubTator text spans and constituted the final evaluation cohort.

Six undergraduate students majoring in intelligent medical engineering, all trained through a shared calibration session to ensure consistency, performed the annotations. Disagreements were adjudicated by three senior reviewers to establish the final annotation guidelines. Annotators were instructed to identify the shortest contiguous passage (≤3 sentences) that substantiated each evidence item. Scores were assigned according to the guidelines, which specified nominal maxima of 20, 30, 20 and 30 for Gene, Variant, Disease and Evidence Type in the absence of Therapy, respectively, and 20 per component across all five fields when Therapy was present. Two annotators labeled each item independently; exact boundary agreement served as the primary reproducibility measure, with score agreement as a secondary metric. Concordant pairs underwent quality-control review, whereas discordant pairs were adjudicated by three senior reviewers to yield a single reference window per item.

### 2.2 WinEvidence framework

WinEvidence maps each Evidence Item to a ranked list of candidate windows through four sequential stages, namely, candidate construction, entity normalization, Stage 1 ranking, and Stage 2 variant reranking (Fig. 1). PubTator-retrieved texts were first parsed into ordered sentence records, each retaining its PMID, sentence identifier, scope, and extracted entities. All contiguous one- to three-sentence windows were then exhaustively enumerated for each PMID. Entity normalization mapped genes to HGNC identifiers, diseases to Mondo terms, and therapies to CIViC terms; variant representations were standardized to their primary HGVS-like form.

**Fig. 1.**
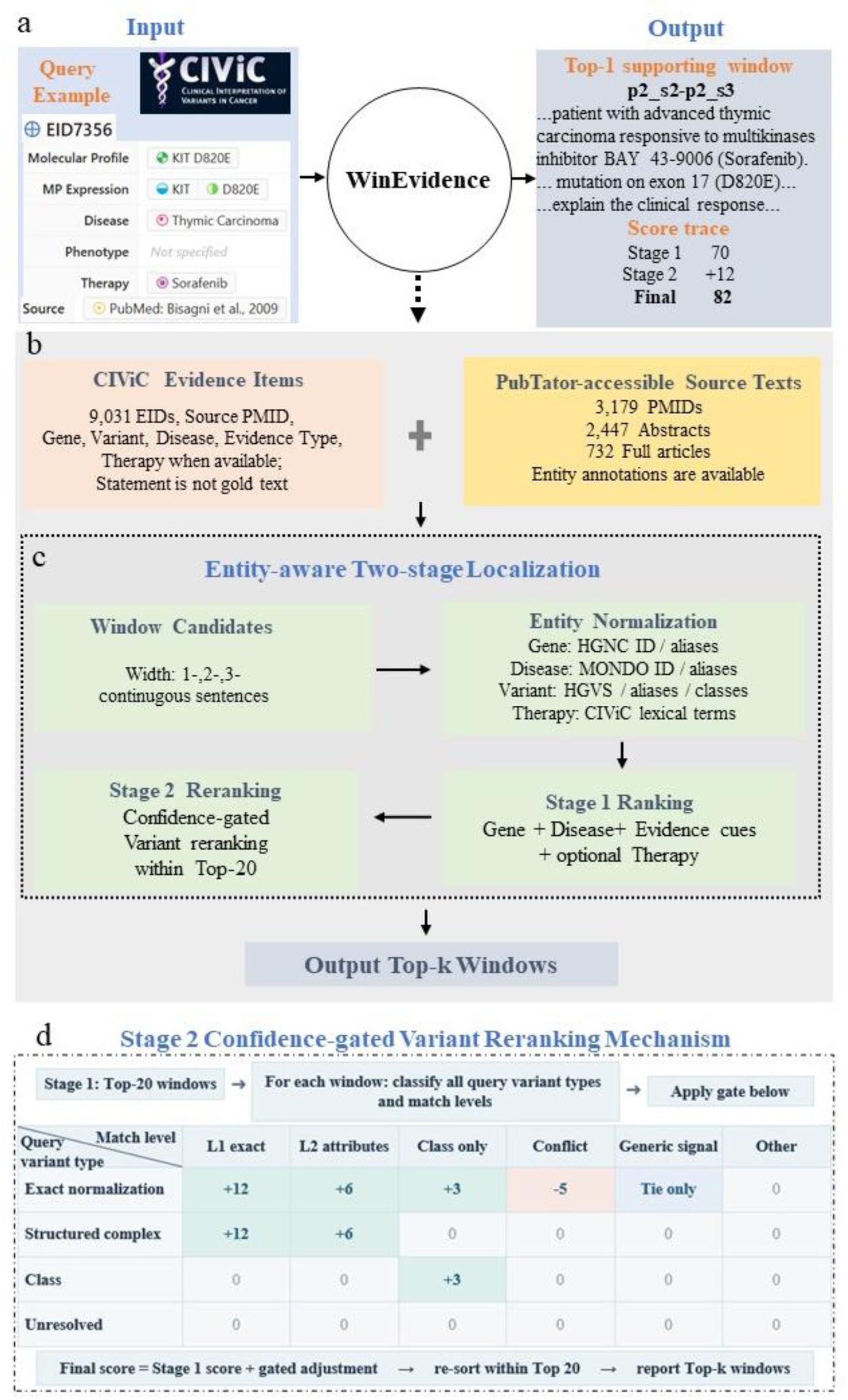
Overview of WinEvidence framework. (a) A structured CIViC Evidence Item is linked to a ranked supporting window. (b) CIViC fields and PubTator-accessible source texts form the inputs. (c) Two-stage deterministic ranking of all contiguous one- to three-sentence windows following entity normalization. (d) Stage 2 applies target-dependent variant adjustments to the top 20 candidates from Stage 1. Note: values are deterministic score adjustments, not learned coefficients.

Stage 1 ranked candidate windows on the basis of Gene, Disease, Evidence Type, and, where applicable, Therapy, deferring variant information to Stage 2 given its variable specificity across records. The Stage 1 score for a candidate window w was computed as:

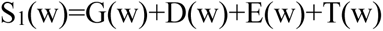

where G, D, E, and T denote the Gene, Disease, Evidence Type, and Therapy component scores, respectively. Exact matches on normalized Gene or Disease identifiers were assigned 20 points, same-type non-target matches 5 points, and absent matches 0 points. Evidence Type cues received 30 points when co-occurring with the query in the same sentence and 15 points otherwise, with locally negated cues penalized by −10 points. When Therapy was present, exact drug or drug-class matches contributed 20 points. To preserve a comparable 0–100 scoring range for records containing Therapy, Evidence Type scores were scaled by two-thirds, and all final scores were truncated to this interval.

Stage 2 applied variant-based adjustments exclusively to the top-K candidates from Stage 1 (K = 20 in the final configuration). Query variants were classified into four categories—exact-normalized, structured-complex, class-level, or unresolved—and candidate evidence was categorized as L1 (exact match), L2 (attribute match), class-only, conflict, generic signal, or other. A confidence gate (Fig. 1d) determined which adjustments were applied according to the variant category. Exact-normalized targets received adjustments of +12, +6, +3, or −5 for L1, L2, class-only, or conflicting matches, respectively; structured-complex targets admitted only L1 or L2 adjustments; class-level targets received +3 for a matching event class; and unresolved targets received no adjustment. The final score was computed as:

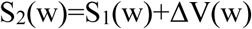

where ΔV denotes the confidence-gated variant adjustment.

### 2.3 Baseline methods and evaluation

Four baselines were restricted to the source PMID, with queries concatenating Gene, Variant, Disease, and Therapy fields, and the first 400 characters of the CIViC Statement. Two BM25 baselines (sentence-level and window-level) used lowercase ASCII tokens (k₁=1.5, b=0.75), the dense baseline used ncbi/MedCPT Encoders, and the cross-encoder baseline used bge-reranker-large. All four baselines shared WinEvidence’s deterministic tie-breaking rule.

For evaluation, reference windows were mapped to PubTator spans using the greater of an exact-containment indicator or a weighted similarity score 0.7R + 0.3J where R denotes normalized string similarity and J token-level Jaccard. A mapping was accepted if it satisfied exact containment, R≥0.50, or J≥0.25. A prediction was deemed correct if sentence-level IoU ≥0.50. The primary outcome was Hit@1; secondary outcomes Hit@5 and mean reciprocal rank (MRR).

### 2.4 Statistical and secondary analyses

Uncertainty was estimated via 10,000 PMID-cluster bootstraps, yielding 95% percentile confidence intervals (CI). Inter-annotator consistency was assessed using exact-boundary agreement, token-level F1, score exact agreement, quadratic-weight Cohen’s kappa, and intraclass correlation coefficient (ICC). Potential selection bias was assessed using chi-square or Fisher’s tests with Holm correction. Ablation studies systematically excluded Gene, Disease, Evidence Type, Therapy, or Stage 2 scoring components. Gated and ungated rerankers were compared, and rank transitions were analyzed.

### 2.5 Full-corpus processing and CPU benchmark

Coverage was evaluated on all 9,031 records, comprising 587,773 candidate windows. Runtime and peak memory were measured over three CPU runs on a 12-core Intel machine (15.7 GiB RAM, Python 3.12.7), excluding retrieval and preprocessing overhead. Results were reported as mean and range.

## 3. Results

### 3.1. Dataset overview and annotation evaluation

Table 1 summarizes the derivation of the annotated and evaluable cohorts from the full CIViC corpus, stratified by evidence type. Among the annotated records, completion rates were comparable between historically retrieved (101/200, 50.5%) and unretrieved records (98/200, 49.0%), yielding 195 evaluable records (101 and 94, respectively). The full corpus comprised 9,031 Evidence Items, predominantly predictive (4,728, 52.4%) and predisposing evidence (2,901, 32.1%). 195 records from 165 PMIDs were successfully mapped to PubTator sentence spans and entered evaluation, comprising 93 predictive (47.7%), 71 predisposing (36.4%), 19 prognostic (9.7%), 7 diagnostic (3.6%), and 5 oncogenic records (2.6%); no functional record was represented. 146 were linked to abstract-only publications, 51 to full-text-enabled publications, and 2 had no accessible PubTator text (Table S1).

**Table 1.** Derivation of the annotated and evaluable datasets from the full CIViC corpus, stratified by Evidence Type.

| Evidence Type | Full Corpus<br>(n=9,031) | Annotated Dataset<br>(n=199) | Evaluable Dataset<br>(n=195) |
|---|---|---|---|
| Diagnostic | 392 (4.3%) | 7 (3.5%) | 7 (3.6%) |
| Functional | 2 (0.0%) | 0 (0.0%) | 0 (0.0%) |
| Oncogenic | 271 (3.0%) | 5 (2.5%) | 5 (2.6%) |
| Predictive | 4728 (52.4%) | 96 (48.2%) | 93 (47.7%) |
| Predisposing | 2901 (32.1%) | 72 (36.2%) | 71 (36.4%) |
| Prognostic | 737 (8.2%) | 19 (9.5%) | 19 (9.7%) |

Table 2 shows high inter-annotator agreement in evidence-window selection and numeric scores. Annotators selected identical window boundaries in 92.8% of records with paired annotations (95% bootstrap CI, 89.2%–96.4%), and mean token-level window F1 was 0.962 (0.940–0.982). Auxiliary scores also showed strong agreement, with exact agreement of 0.874, quadratic-weighted Cohen’s κ of 0.918, and ICC(A,1) of 0.915. Completed and uncompleted records differed in Evidence Type composition but not in other sampling variables (Table S2).

**Table 2.** Summary of inter-annotator agreement on the annotated dataset.

| Metric | No. of Items | Estimate | 95% Bootstrap CI* |
|---|---|---|---|
| Window exact agreement | 195 | 0.928 | 0.892–0.964 |
| Mean token-level window F1 | 195 | 0.962 | 0.940–0.982 |
| Score exact agreement | 198 | 0.874 | 0.823–0.919 |
| Quadratic-weighted Cohen’s κ | 198 | 0.918 | 0.872–0.955 |
| ICC(A,1) | 198 | 0.915 | 0.865–0.954 |

\*CI: confidential interval

### 3.2. Main localization performance

Across the 195 sentence-mapped Evidence Items, WinEvidence ranked the reference evidence window first for 95 records, yielding a Hit@1 of 0.487 (95% PMID-cluster bootstrap CI, 0.401–0.570), a Hit@5 of 0.790 (0.726–0.848), and an MRR of 0.596 (0.524–0.663) (Fig. 2). WinEvidence achieved the highest value for all three metrics. Its Hit@1 was approximately twice that of sentence-level BM25 and more than double those of window-level BM25 and MedCPT. The corresponding MRR advantage indicated that the performance gain extended beyond the Top-1 threshold to the overall ordering of correct windows. marginal Hit@5 difference relative to sentence-level BM25 suggested that structured scoring contributed most prominently to early-rank prioritization, whereas the substantial Hit@5 advantages over the two window-based baselines extended to broader Top-5 localization.

**Fig. 2.**
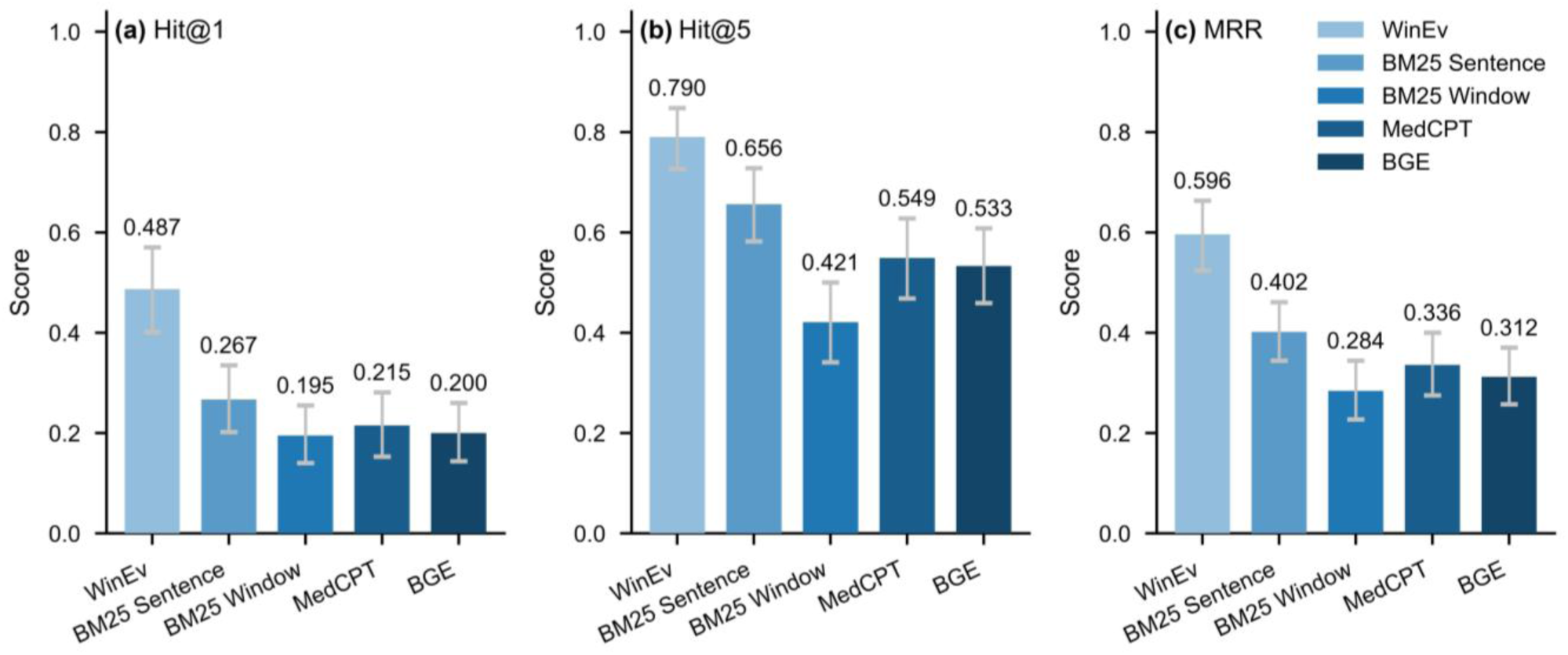
Overall localization performance of WinEvidence compared to baseline methods on the 195 sentence-mapped EIDs. Error bars represent 95% confidence intervals (CIs) estimated via PMID-cluster bootstrap resampling.

### 3.3. Component contributions and variant gating

Fig. 3 demonstrates that component ablation primarily influenced the early-rank placement of reference evidence windows. The removal of Evidence Type cues yielded the largest reduction in Hit@1, exhibiting a paired difference of 0.077 between the full model and the ablated configuration (95% PMID-cluster CI, 0.030–0.129). This was followed by Gene (0.062; 0.026–0.103) and Variant (0.041; 0.015–0.074). While the effects on Hit@5 were directionally consistent, they were generally more modest, with all corresponding confidence intervals encompassing zero. Regarding MRR, the exclusion of Gene and Variant cues resulted in performance decrements of 0.037 (0.016–0.061) and 0.033 (0.013–0.058), respectively. Notably, the reductions in Hit@1 associated with Evidence Type, Gene, and Variant were observed in over 99% of bootstrap replicates (Table S3), identifying these components as critical determinants of early-rank accuracy. The estimated contributions of Disease and Therapy were less pronounced or statistically uncertain. Specifically, Therapy ablation resulted in negligible variance across all metrics, which is likely to reflect its optional presence within CIViC Evidence Items.

**Fig 3.**
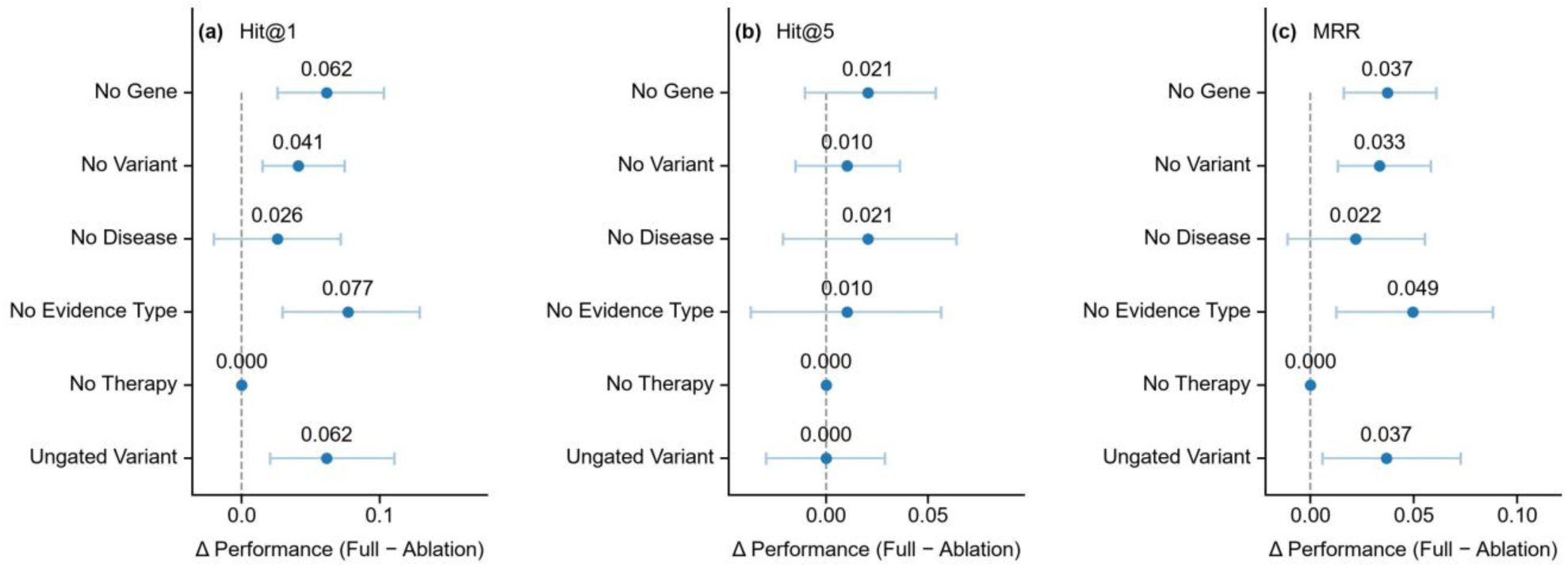
Component and variant-design ablations. Points are paired Full-minus-comparator differences; horizontal bars are 95% PMID-cluster bootstrap intervals. Positive Full-minus-comparator values favor the complete WinEvidence configuration.

Collectively, these findings indicate that entity-aware scoring contributes more decisively to the early-rank prioritization of reference evidence windows than to their broader inclusion within the top five results. At the record level, ablation shifted the first correct rank for 117 of the 195 evaluable Evidence Items (Fig. S2), suggesting that the impact of individual scoring components is highly heterogeneous across different records.

Furthermore, comparing with ungated reranking, the confidence-gated full model improved Hit@1 by 0.062 (95% PMID-cluster CI, 0.020–0.111) and MRR by 0.037 (0.006–0.072), with effect directions maintained in 99.87% and 99.13% of bootstrap replicates, respectively (Fig. 3 and Table S3). The difference in Hit@5 was negligible (0; −0.029 to 0.029). Combined these observations with the No Variant ablation results, our findings indicate that while variant evidence provides valuable ranking information, a confidence-dependent application strategy proves significantly superior to uniform adjustment.

### 3.4. Confidence-gated Stage 2 rank transitions

Fig. 4 shows that confidence-gated Stage 2 reranking improved the first correct rank for 15 of the 195 evaluable Evidence Items (7.7%), left it unchanged in 178 (91.3%), and degraded it in 2 (1.0%). The number of records with a correct Top-1 window increased from 87 following Stage 1 to 95 after Stage 2, yielding a Top-1 rescue proportion of 8.1%. Notably, none of the 87 Stage 1 Top-1 successes was displaced, indicating that Stage 2 functioned as a selective correction mechanism. Consequently, the observed gain in Hit@1 was primarily attributable to records in which variant evidence resolved ambiguity among top Stage 1 candidates.

**Fig. 4.**
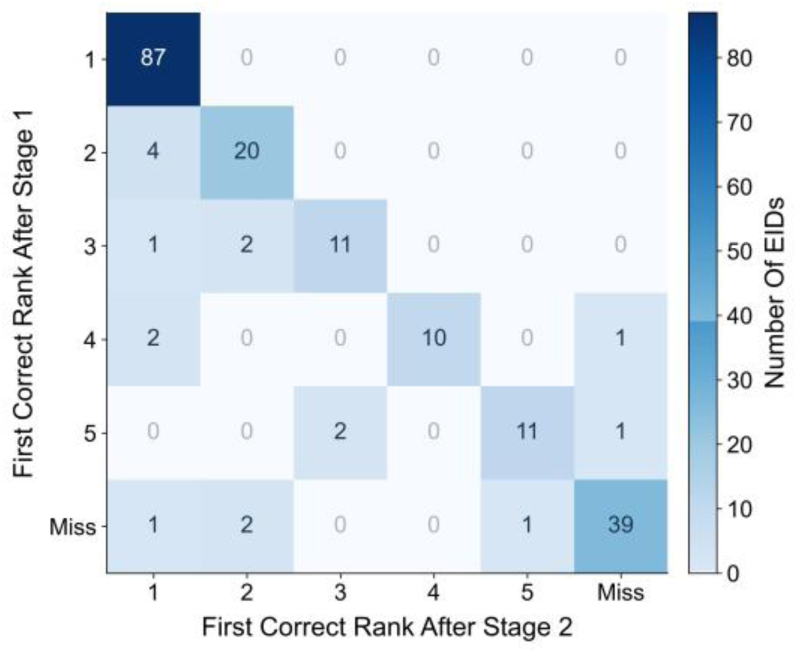
Transitions in first-correct-rank following confidence-gated Stage 2 variant reranking. The matrix displays the number of Evidence Items (EIDs) transitioning between different rank categories. The vertical axis represents the first-correct-rank after Stage 1, and the horizontal axis represents the rank after Stage 2. Cells positioned to the left of the diagonal indicate performance improvements, whereas those to the right denote deteriorations. The “Miss” category represents cases with no correct result within the top five ranks.

Post hoc inspection of three representative Top-1 discordances elucidated the distinct underlying sources of disagreement with the annotated evidence windows (Table S4). For EID8571, the reference window encompassed both the queried nucleotide change and the alternative protein notation p.W88X, yet it remained outside the Top 5, suggesting an incomplete exploitation of equivalent variant representations. For EID5679, Stage 2 reranking elevated the reference window from outside the Top 5 to rank 2; however, both the reference window and the top-ranked title received an identical +12 variant adjustment, resulting in a final score tie. For EID44, both the predicted title and the annotated conclusion described the inhibition of PDGFRA D842V by crenolanib, indicating a potentially acceptable alternative supporting passage. Collectively, these cases highlight persistent limitations in variant alignment and the discrimination of similarly scored passages, while underscoring that discordance with the annotated window does not inherently preclude the presence of relevant evidence.

### 3.5. Subgroup Performance

Table 3 summarizes performance stratified by Evidence Types and variant characteristics. Among the two largest subgroups of Evidence Types, predisposing records achieved a Hit@1 of 0.563 (95% PMID-cluster CI, 0.409–0.700), a Hit@5 of 0.859 (0.767–0.935), and an MRR of 0.674 (0.555–0.780), whereas predictive records achieved 0.462 (0.347–0.581), 0.785 (0.691–0.871), and 0.581 (0.485– 0.677), respectively. Prognostic records achieved a Hit@1 of 0.474, a Hit@5 of 0.737, and an MRR of 0.561, albeit based on only 19 records. The diagnostic and oncogenic subgroups comprised merely 7 and 5 records, respectively, precluding robust statistical inference. Across these larger subgroups, WinEvidence consistently achieved higher point estimates than all baselines across all metrics in larger subgroups (Table S5).

**Table 3.**
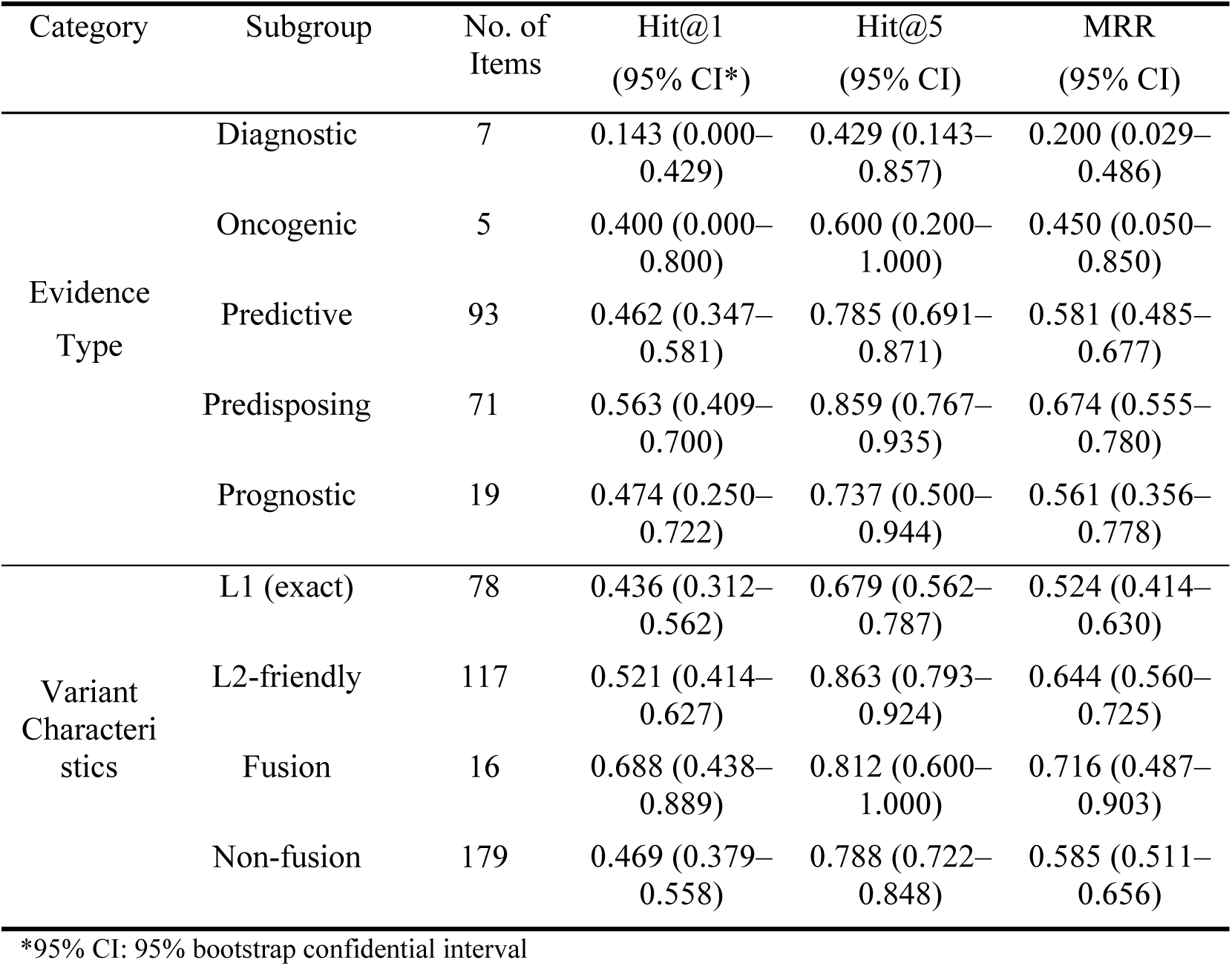
WinEvidence performance comparison in subgroups.

| Category | Subgroup | No. of Items | Hit@1<br>(95% CI*) | Hit@5<br>(95% CI) | MRR<br>(95% CI) |
|---|---|---|---|---|---|
| Evidence<br>Type | Diagnostic | 7 | 0.143 (0.000–0.429) | 0.429 (0.143–0.857) | 0.200 (0.029–0.486) |
|  | Oncogenic | 5 | 0.400 (0.000–0.800) | 0.600 (0.200–1.000) | 0.450 (0.050–0.850) |
|  | Predictive | 93 | 0.462 (0.347–0.581) | 0.785 (0.691–0.871) | 0.581 (0.485–0.677) |
|  | Predisposing | 71 | 0.563 (0.409–0.700) | 0.859 (0.767–0.935) | 0.674 (0.555–0.780) |
|  | Prognostic | 19 | 0.474 (0.250–0.722) | 0.737 (0.500–0.944) | 0.561 (0.356–0.778) |
| Variant Characteristics | L1 (exact) | 78 | 0.436 (0.312–0.562) | 0.679 (0.562–0.787) | 0.524 (0.414–0.630) |
|  | L2-friendly | 117 | 0.521 (0.414–0.627) | 0.863 (0.793–0.924) | 0.644 (0.560–0.725) |
|  | Fusion | 16 | 0.688 (0.438–0.889) | 0.812 (0.600–1.000) | 0.716 (0.487–0.903) |
|  | Non-fusion | 179 | 0.469 (0.379–0.558) | 0.788 (0.722–0.848) | 0.585 (0.511–0.656) |

\*95% CI: 95% bootstrap confidential interval

Performance also varied across variant characteristic subgroups. The L2 attribute-based group achieved a Hit@1 of 0.521 (0.414–0.627), a Hit@5 of 0.863 (0.793–0.924), and an MRR of 0.644 (0.526–0.715), comparing with 0.436 (0.312–0.562), 0.679 (0.562–0.787), and 0.524 (0.414–0.630) for L1 exact matches, respectively. These findings suggest that attribute-based variant matching effectively supported localization, although inter-subgroup differences remain descriptive. Similarly, fusion records exhibited numerically higher performance than non-fusion records, with a Hit@1 of 0.688 versus 0.469, a Hit@5 of 0.812 versus 0.788, and an MRR of 0.716 versus 0.585, though the fusion subgroup was limited to 16 records. Furthermore, across both representation and fusion-status groups, WinEvidence attained the highest Hit@1 and MRR point estimates, while its Hit@5 was either the highest or tied for the highest (Table S5).

Additionally, performance stratified by literature scope and historical retrieval status revealed distinct patterns (Table S6). Regarding literature scope, WinEvidence achieved a Hit@1 of 0.514 (0.411–0.610), a Hit@5 of 0.826 (0.758–0.888), and an MRR of 0.625 (0.543–0.701) for abstract-only records, compared with 0.412 (0.269–0.560), 0.686 (0.542–0.816), and 0.516 (0.386–0.641) for full-text records, respectively. The uniform performance degradation observed in full-text records across all evaluated methods indicates a shared scope-related effect. Conversely, stratification by historical retrieval status demonstrated that model performance was independent of retrieval history. WinEvidence achieved nearly identical Hit@1 estimates for historically retrieved and unretrieved records (0.485 vs. 0.489), while consistently attaining the highest point estimates across all three metrics in both subgroups.

### 3.6. Full-corpus operation and software implementation

Table 4 shows that applying WinEvidence to all 9,031 analyzable Evidence Items yielded at least one ranked candidate window for 8,996 records, corresponding to a processing coverage of 99.61%. The remaining 35 records (0.39%) lacked available candidate window within the frozen PubTator-derived corpus for their respective source PMIDs. Across the full dataset, WinEvidence processed 587,773 candidate windows, highlighting its robust capacity for generating ranked outputs at scale. Execution required a mean wall-clock time of 253.2 s (range 249.4–260.4 s) and mean peak memory of 6.44 GiB (range 6.16–6.61 GiB) across three runs on a conventional 12-core desktop, demonstrating feasibility without dedicated accelerator hardware.

**Table 4.** Performance and coverage metrics of WinEvidence on the full CIViC corpus.

| Metric | Value |
|---|---|
| Total analyzable CIViC Evidence Items | 9,031 |
| Records with ≥1 ranked candidate window | 8,996 (99.61%) |
| Records without any candidate window | 35 (0.39%) |
| Total candidate windows generated | 587,773 |
| Wall-clock time, mean (range) | 253.2 s (249.4–260.4) |
| Peak process-tree memory, mean (range) | 6.44 GiB (6.16–6.61) |
| Single-record ranking latency, median (IQR,* 95th percentile) | 4.83 ms (3.61–7.52; 112.75 ms) |

\*IQR: interquartile range

WinEvidence was implemented as a local web-based application that organizes source-data preparation, sentence splitting, entity alignment, candidate generation, evidence ranking, evaluation, and review into a sequential workflow (Fig. 5). By retaining local CPU execution, the system enables corpus-scale evidence localization on ordinary desktop hardware.

**Fig. 5.**
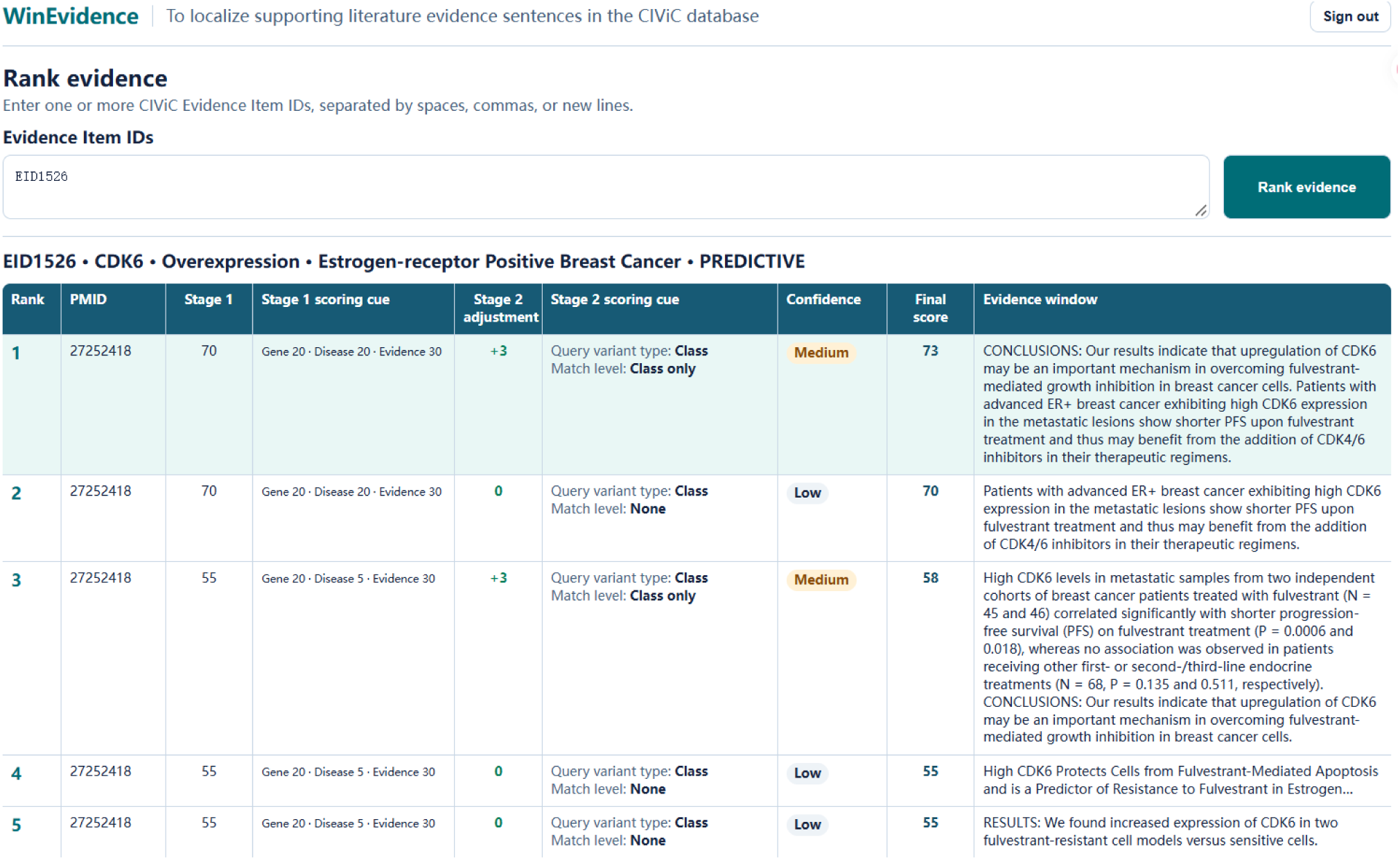
User interface of the WinEvidence web application demonstrating the evidence review process. The interface displays the query input for a specific CIViC Evidence Item and the resulting ranked list of supporting text windows. The system provides detailed interpretability by listing the scoring cues for Stage 1 and Stage 2 adjustments, alongside confidence scores and the final evidence text, facilitating transparent manual review by domain experts.

## 4. Discussion

The central finding of this study is that explicitly encoding the structured record behind an Evidence Item substantially improves within-document evidence-window ranking, even without any task-specific model training. WinEvidence outperformed the lexical, dual-encoder, and cross-encoder baselines, indicating that its advantage extends beyond providing an inspectable implementation of evidence retrieval. By applying structured domain priors and variant-matching rules to the prioritization process, WinEvidence demonstrated the value of adapting ranking to the structured interpretation under review. Contrary to the intuition that more precise signals invariably enhance performance, our results reveal that a sharper entity signal does not automatically improve ranking. Specifically, applying variant cues uniformly rather than through a gating mechanism led to a decline in performance, with Hit@1 dropping by 0.062 and MRR by 0.037. This suggests that variant information is most effective when used to gate reranking rather than to adjust scores uniformly, as its complete removal also resulted in a performance drop (Hit@1 by 0.041; MRR by 0.033). These mechanistic insights into variant gating and stage-wise reranking underscore the importance of tailored evidence integration in retrieval systems.

Importantly, this interpretation aligns with PM-Search, which revealed that evidence quality requires modeling beyond general document relevance []. Similarly, a recent precision-oncology natural language processing evaluation demonstrated that entity recognition was considerably more reliable than extracting inter-entity relations [30]. EDEL further indicated that structured CIViC and OncoKB entries enhanced retrieval of publications for knowledgebase curation. Leveraging PubTator 3.0, WinEvidence extends this evidence-aware approach from document selection to within-document passage ranking by utilizing known Evidence Items to prioritize supporting windows for direct inspection.

Notably, we observed substantially stronger performance with WinEvidence compared to BGE, while MedCPT achieved performance comparable to BGE. This contrasts with the CIViC-Fact study, which reported BGE as the strongest retrieval approach among various NLP models including MedCPT and was selected to supply passages for downstream claim verification [34]. Instead of asserting a general superiority of rule-based retrieval over neural approaches — a comparison confounded by differing candidate units, queries, annotations, and evaluation metrics across the two studies, we attributed this discrepancy to the distinct retrieval objectives applied to the same CIViC records. Specifically, CIViC-Fact addressed verification by linking structured cancer-variant claims to expert-annotated evidence for classification, utilizing BGE to retrieve 1000-character passages for downstream processing; WinEvidence tackled localization by ranking contiguous one- to three-sentence windows within known source publications to directly expose specific supporting spans.

Beyond ranking accuracy, the practical utility of WinEvidence in curation settings is underscored by three core properties. First, it achieved near-complete coverage, successfully linking 99.61% of CIViC evidence items to candidate windows despite corpus heterogeneity. Second, it is computationally efficient, operating on standard CPUs without task-specific training, thus facilitating routine deployment. Third, its deterministic and transparent nature enables curators to inspect the specific field and variant-match contributions behind each recommendation. By shifting the curation workflow from exhaustive full-text searching to the targeted inspection of ranked candidates, these features effectively alleviate review bottlenecks. WinEvidence therefore serves as an evidence-inspection aid for curators and clinical professionals, ensuring expert judgment as the final arbiter. Crucially, the system is not intended to automate curation or replace verification; rather, its reproducibility and transparent design ensure it operates as a complementary tool within existing verification pipelines.

Three boundaries define the scope of these findings. First, the evaluation relies on a challenge-enriched internal cohort in which only a subset of items could be mapped to sentence spans, with the majority being abstract-based. The observed advantage therefore characterizes this enriched regime and requires re-examination on unenriched, full-text-rich cohorts. Second, the study is confined to CIViC and a frozen corpus; thus, generalization to other knowledge bases and dynamically updated literature remains untested. Third, the scoring weights and gating mechanisms are hand-designed rather than learned. While our results establish that the structure of the weighting is consequential, they do not demonstrate that the specific parameter values are optimal.

## 5. Conclusions

WinEvidence presents a transparent, training-free framework for linking structured CIViC Evidence Items to ranked supporting passages within their source publications. By integrating exhaustive short-window generation, entity-aware scoring, and confidence-gated variant reranking, the framework significantly improved early-rank localization compared to aligned lexical and zero-shot dense baselines, while preserving fully inspectable decision-making processes. Furthermore, its high corpus coverage, efficient CPU-based execution, and dedicated review interface establish WinEvidence as a robust evidence-inspection tool for knowledgebase curators, biomedical researchers, and clinical professionals. Ultimately, this framework provides a solid foundation for the external validation and human-centered evaluation of passage-level provenance, while firmly maintaining expert review as the definitive decision-making step.

## Declarations

### Supplementary materials

Table S1 Availability of PubTator-annotated texts across the full corpus and annotated datasets. Table S2 Assessment of annotation-completion imbalance across categories within the frozen 400-EID sampling frame. Table S3 Paired performance differences for component ablations and alternative variant gating strategies. Table S4 Representative Top-1 localization discordances and manual interpretations. Table S5 Baseline localization performance across Evidence Types and variant characteristics. Fig. S1 Distribution of evidence types between completed and incomplete annotation records. Fig. S2 Record-level changes in first correct rank across scoring configurations. Record-level changes in the first correct rank across various scoring configurations. The Y-axis displays selected Evidence Identifiers (EIDs) that exhibited rank changes to enhance visual clarity, while the color gradient represents the first correct rank (where 6 indicates the target was not retrieved in the Top-5).

### Ethics statement

This study used publicly available CIViC records and PubTator-derived biomedical literature. Manual annotation was restricted to identifying supporting evidence windows in published articles. No participants were recruited, and no identifiable individual-level patient data were collected or analyzed. Accordingly, ethics committee approval and informed consent were not required for this study.

### CRediT authorship contribution statement

Ming Dai: Writing - original draft, Visualization, Validation, Methodology, Investigation, Formal analysis. Xiaolin Sun: Writing - original draft, Visualization, Validation, Software, Investigation, Formal analysis, Funding acquisition. Mengxi Chen: Writing – review & editing, Data curation, Formal analysis. Peiqian Zhuang: Writing – review & editing, Data curation, Formal analysis. Junren Jiang: Writing – review & editing, Data curation. Yiyang Song: Writing – review & editing, Data curation. Yi Shen: Writing – review & editing, Data curation. Lidan Luo: Writing – review & editing, Data curation. Yangri He: Writing – review & editing, Data curation. Dao-Ling Huang: Writing – review & editing, Conceptualization, Data curation, Formal analysis, Supervision, Funding acquisition.

## Acknowledgement

We thank Prof. Qijun Hong from Arizona State University for insightful discussion.

## Data and code availability

The data, codes and software are available at https://github.com/Huang-lab-2024/WinEvidence.

