## Supplemental Table S1 for "WinEvidence: A Training-free, Entity-aware Framework for Localizing Supporting Literature Evidence Sentences in the CIViC Database"

Table S1. Availability of PubTator-annotated texts across the full corpus and annotated datasets

| Text Availability | Source PMIDs, | Linked CIViC Records | Mean Records  per PMID | Annotated EIDs, | Evaluable EIDs, |
| --- | --- | --- | --- | --- | --- |
| Abstract-only | 2,447 (77.0%) | 4,879 (54.0%) | 1.99 | 146 (73.4%) | 144 (73.8%) |
| Full-text-enabled | 732 (23.0%) | 4,117 (45.6%) | 5.62 | 51 (25.6%) | 51 (26.2%) |
| Not Available | 4 | 35 (0.4%) | – | 2 (1.0%) | 0 |
| Total | 3,179 (100%) | 9,031 (100%) | – | 199 (100%) | 195 (100%) |
